# Vowel Acoustic Differences Between Cognitively Unimpaired *APOE*-ε4 Carriers and Noncarriers

**DOI:** 10.64898/2026.12.09.26370088

**Authors:** Hengru Liu, Zahra Einalou, Mehrdad Dadgostar, Alberto Serrano-Pozo, Brian D. Richburg, Kathryn Newkirk, Marziye Eshghi

**Affiliations:** Mass General Brigham University of Health Professions, Charlestown, MA, USA; Athinoula A. Martinos Center for Biomedical Imaging, Charlestown, MA, USA; Massachusetts General Hospital, Department of Neurology, Harvard Medical School, Boston, MA, USA; Massachusetts Alzheimer’s Disease Research Center (MADRC), Charlestown, MA, USA; Massachusetts General Hospital, Department of Radiology, Harvard Medical School, Boston, MA, USA

**Keywords:** Alzheimer’s disease, *APOE*-ε4, cognitively unimpaired older adults, vowel acoustics, vowel space area, formant variability, speech biomarkers

## Abstract

**Introduction:** *APOE*-ε4 carriage increases the risk of late-onset Alzheimer’s disease (AD) and may be associated with subtle motor changes before cognitive impairment is clinically apparent. Speech production, which requires coordinated cognitive, linguistic, and sensorimotor processes, offers a potential window into these early changes. Within speech, vowel formants provide acoustic indices of vocal tract configuration, enabling quantification of vowel-space organization and centralization, while vowel duration provides a complementary measure of production timing. We examined whether formant-based vowel measures and vowel duration differed by *APOE*-ε4 carrier status and evaluated how well acoustic measures, demographic variables, and their combination distinguished carriers from noncarriers.

**Methods:** In this exploratory cross-sectional study, 89 cognitively unimpaired older adults, including 27 *APOE*-ε4 carriers and 62 noncarriers, remotely recorded each of four corner vowels (/i/, /æ/, /ɑ/, and /u/) twice in fixed carrier phrases. The five acoustic outcomes were repetition-averaged triangular vowel space area, quadrilateral vowel space area, vowel articulation index, formant centralization ratio, and mean vowel duration. Group comparisons were adjusted for age and sex, with false discovery rate (FDR) correction across the five outcomes. Vowel-specific comparisons were corrected separately across the four vowels. We evaluated three radial basis function support vector machine models using acoustic measures alone, demographics alone (age, sex, and education), or both. Each model was evaluated using leave-one-out cross-validation, with imputation, feature selection, and standardization performed within each training fold.

**Results:** Three acoustic measures (i.e., quadrilateral vowel space area, repetition-averaged triangular vowel space area, and mean vowel duration) differed between carriers and noncarriers before covariate adjustment (*p* < 0.05). After adjustment for age, sex, and education, carriers showed larger repetition-averaged triangular vowel space area and shorter vowel duration, but neither survived FDR correction (both *q* = .122). Mean duration was shorter in carriers for each of the four vowels, although no vowel-specific difference survived FDR correction (all *q* ≥ .101). Cross-validated area under the receiver operating characteristic curve (AUC) was 0.580 (95% CI, 0.428–0.722) for demographics alone, 0.670 (95% CI, 0.516–0.805) for acoustic measures alone, and 0.725 (95% CI, 0.591–0.839) for the combined model.

**Discussion:** Vowel-space area and duration showed exploratory associations with *APOE*-ε4 carrier status, but no group difference survived FDR correction. Acoustic measures alone provided modest discrimination under internal cross-validation. The combined model had the highest observed AUC, although the incremental value of acoustic measures beyond demographics remains uncertain. Independent replication and biomarker-informed longitudinal studies are needed to establish reproducibility and determine whether these measures relate to AD neuropathologic change or subsequent cognitive change.

## 1 Introduction

The ε4 allele of the apolipoprotein E gene (*APOE*-ε4) is the most prominent genetic risk factor for late-onset, sporadic Alzheimer’s disease (AD), with dose-dependent associations with disease risk and earlier age at onset (Sando et al., 2008; Michaelson, 2014; Neu et al., 2017). *APOE*-ε4 is associated with amyloid-β deposition, tau pathology, and alterations in lipid metabolism and neural function (DiBattista et al., 2016; Serrano-Pozo et al., 2021; Yang et al., 2023; Aamand et al., 2024; He et al., 2024; Jackson et al., 2024; Chen et al., 2025; Das et al., 2026). *APOE*-ε4 carriage is also associated with a greater risk of cognitive decline and incident dementia (Bretsky et al., 2003; Gharbi-Meliani et al., 2021). Although carrying the *APOE*-ε4 allele, especially in homozygosis, markedly increases the odds of accumulating AD neuropathologic changes (ADNC) (Fortea et al., 2024), genotype alone does not indicate whether and when genetic susceptibility and ADNC will manifest as functional change. Thus, characterizing subtle behavioral differences in cognitively unimpaired carriers may help identify candidate functional measures for subsequent longitudinal and biomarker-informed investigation.

Speech acoustics offer a potential means of characterizing such functional variation because speech production requires the coordinated integration of cognitive, linguistic, sensorimotor, and neuromuscular processes. *APOE*-ε4 carriage has been associated with more rapid motor decline and may modify the relationship between motor function and subsequent dementia risk (Buchman et al., 2009; He et al., 2023). Preliminary studies in cognitively unimpaired *APOE*-ε4 carriers have reported differences in lower-lip kinematics and exploratory patterns of craniofacial muscle activity during speech (Dadgostar et al., 2025; Eshghi et al., 2026). Using spectral, temporal, and phonatory features extracted from spontaneous speech, Tavakoli et al. (2026) reported an accuracy of 0.89, a balanced accuracy of 0.84, and an area under the receiver operating characteristic curve (AUC) of 0.75 for *APOE*-ε4 carrier classification under internal cross-validation. Although these findings motivate further investigation, classification using a broad feature set does not establish which specific dimensions of speech production differ between carriers and noncarriers.

Vowel acoustics may be particularly informative in this context. Vowels are produced through coordinated configurations of the tongue, lips, and jaw that shape the vocal tract and its resonant frequencies, or formants (Kent and Rountrey, 2020). The first and second formant frequencies (F1 and F2) are primarily associated with vowel height and anterior–posterior tongue position, respectively (Kent and Kim, 2003; Lee et al., 2015). Eliciting corner vowels in fixed carrier phrases provides a controlled context for examining these acoustic characteristics while limiting variation in phonetic context and linguistic demands. These measurements reflect the acoustic consequences of vocal-tract configuration rather than directly measuring articulatory movement or neuromuscular function.

Vowel-space organization and timing represent two complementary dimensions of vowel production. Vowel space area (VSA) describes the geometric area enclosed by selected vowel coordinates in the F1–F2 plane. Triangular and quadrilateral VSA summarize configurations formed by three and four corner vowels, respectively. The vowel articulation index (VAI) and formant centralization ratio (FCR) describe formant relationships associated with vowel centralization (Kent and Kim, 2003; Sapir et al., 2010; Skodda et al., 2012; Caverlé and Vogel, 2020). Vowel duration adds a temporal dimension. Examining these measures together allows differences in the spatial organization of the acoustic vowel system to be evaluated alongside differences in production timing.

Research in symptomatic neurodegenerative populations provides a rationale for investigating these dimensions. In motor neurodegenerative diseases such as Parkinson’s disease and amyotrophic lateral sclerosis, reduced VSA, lower VAI, increased FCR, and alterations in F1 and F2 have been associated with articulatory undershoot, impaired fine motor control, reduced speech intelligibility, and compromised functional communication (Rusz et al., 2013; Kim et al., 2023; DeSilva et al., 2024; Mou et al., 2025; Haenssler et al., 2026). Evidence in AD and mild cognitive impairment (MCI) is more limited and varies across languages and tasks. In AD, reduced vowel space has been reported during spontaneous speech in English, whereas no comparable reduction was detected during oral reading in Spanish (Shamei et al., 2023). Longer vowel durations have been reported during spontaneous speech in speakers with progressive nonfluent aphasia²⁸ and during reading in speakers with MCI (Jarrold et al., 2014; Themistocleous et al., 2018a). Formant characteristics and vowel duration have also contributed to distinguishing individuals with MCI from cognitively unimpaired controls (Themistocleous et al., 2018b). These findings concern distinct clinical populations and elicitation contexts. Whether these disease-associated patterns extend to cognitively unimpaired *APOE*-ε4 carriers remain uncertain.

Despite growing interest in speech-based measures of AD and cognitive impairment, targeted characterization of vowel production in cognitively unimpaired *APOE*-ε4 carriers remains limited (Vigo et al., 2022; Cera et al., 2024). The present study addresses this gap by jointly examining global vowel-space organization and mean vowel duration during a controlled, remotely administered carrier-phrase task. Drawing on findings from symptomatic neurodegenerative populations, we hypothesized that cognitively unimpaired *APOE*-ε4 carriers would exhibit longer vowel duration, smaller vowel-space area, and greater vowel centralization. These directional hypotheses represent an extrapolation to individuals without clinically detectable cognitive impairment but at increased risk of developing the clinical symptoms of AD. To complement the global measures, we examined whether group differences in F1, F2, and duration varied across the four corner vowels. In a separate exploratory classification analysis, we evaluated how well three sets of predictors distinguished *APOE*-ε4 carriers from noncarriers: the five acoustic measures alone, demographic variables alone (age, sex, and education), and acoustic and demographic variables combined. The demographic-only model provided a reference for interpreting the discrimination achieved by the combined model. The primary goal was to identify interpretable acoustic differences associated with carrier status that warrant further study for their reliability, biological relevance, and longitudinal significance.

## 2 Methods

### 2.1 Participants

This cross-sectional study included 89 unique cognitively unimpaired older adults recruited through the Speech Physiology and Neurobiology of Aging and Dementia Laboratory at the Mass General Brigham University of Health Professions. Participants were classified by *APOE*-ε4 carrier status based on genotyping of blood-derived DNA. The ε4-carrier group (ε4+) included 27 participants, of whom 26 were heterozygotes (ε3/ε4) and one was a homozygote (ε4/ε4) (16 females and 11 males; age range, 56–76 years; mean age, 67.44 years; SD, 5.4 years). The ε4-noncarrier group (ε4−) comprised 62 participants who were homozygous for the ε3 allele (ε3/ε3) (35 females and 27 males; age range, 57–88 years; mean age, 72.06 years; SD, 7.1 years). No participants in the analytic sample carried an *APOE*-ε2 allele.

Participants were native speakers of American English and were excluded if they had a history of speech or language disorder, neurological disease, or psychoactive medication use that could affect speech production or cognitive performance. Cognitive status was evaluated using the Montreal Cognitive Assessment (MoCA), Mini-Mental State Examination (MMSE), and comprehensive neuropsychological testing. Participants were classified as cognitively unimpaired if their neuropsychological performance did not meet the Jak/Bondi actuarial criteria for MCI (Bondi et al., 2014).

### 2.2 Speech recording protocol

Speech recordings were collected remotely using the Lexis Audio Editor application (Pamsys, Greece) installed on participants’ personal devices. Participants received standardized instructions to record in a quiet environment and to maintain a consistent distance between the device microphone and their mouth throughout the recording. Recordings were saved as uncompressed 16-bit WAV files at a sampling rate of 44.1 kHz.

Participants produced four fixed carrier phrases designed to elicit the corner vowels /ɑ/, /i/, /æ/, and /u/: “Say bop again,” “Say beep again,” “Say bap again,” and “Say boop again,” respectively. The carrier phrases were selected to elicit each target vowel in comparable phonetic contexts, thereby minimizing coarticulatory variation and supporting consistent formant extraction across participants. Each phrase was produced twice, yielding two tokens per target vowel for acoustic analysis. Prior to analysis, all recordings were visually and auditorily inspected for signal quality. Recordings with substantial acoustic interference or insufficient signal quality were excluded. Individual target-vowel tokens were manually segmented from each carrier phrase using Praat (version 6.4.44).

### 2.3 Acoustic features

Vowel production was characterized using five acoustic measures spanning vowel-space organization and production timing: repetition-averaged triangular vowel space area (REPAVG_tVSA), quadrilateral vowel space area (qVSA), vowel articulation index (VAI), formant centralization ratio (FCR), and mean vowel duration (DUR_mean). The four formant-based indices were derived from first- and second-formant frequencies (F1 and F2), which provide acoustic correlates of vocal-tract configuration. F1 is inversely related to tongue height, whereas F2 primarily reflects anterior–posterior tongue position. These measures characterize the acoustic consequences of vowel production rather than directly measuring articulatory movement.

REPAVG_tVSA was included as an established, interpretable summary of peripheral vowel-space organization based on /i/, /ɑ/, and /u/. These vowels represent high-front, low-back, and high-back rounded configurations, respectively, sampling contrasting regions of the F1–F2 plane. This conventional three-vowel configuration summarizes acoustic dispersion across vowel-height and front–back contrasts, whereas qVSA additionally incorporates the low-front vowel /æ/ to characterize the four-vowel configuration (Kuo and Berry, 2023). For REPAVG_tVSA, F1 and F2 were averaged within each vowel category across all valid repetitions, and the triangular (/i/, /a/, /u/) area was computed from these mean coordinates, this avoids relying on any single token. In contrast, qVSA (the area of the /i/, /æ/, /a/, /u/ quadrilateral), VAI, and FCR were computed from one repetition per speaker. This repetition was selected automatically from those that met predefined formant-range and vowel-order criteria, as the one closest to predefined target formant values for each vowel. Because these three measures rest on a single repetition, they may be more sensitive to token selection than the repetition-averaged measure.

REPAVG_tVSA and qVSA quantify the geometric area enclosed by the selected vowel coordinates in the F1–F2 plane. VAI and FCR characterize vowel centralization using ratios of corner-vowel formants; lower VAI and higher FCR indicate greater centralization 19,21. Because VAI and FCR are reciprocals, they provide alternative representations of the same formant relationship rather than independent acoustic dimensions. The area- and ratio-based indices characterize complementary aspects of vowel-space organization (see Table 1).

**Table 1.**
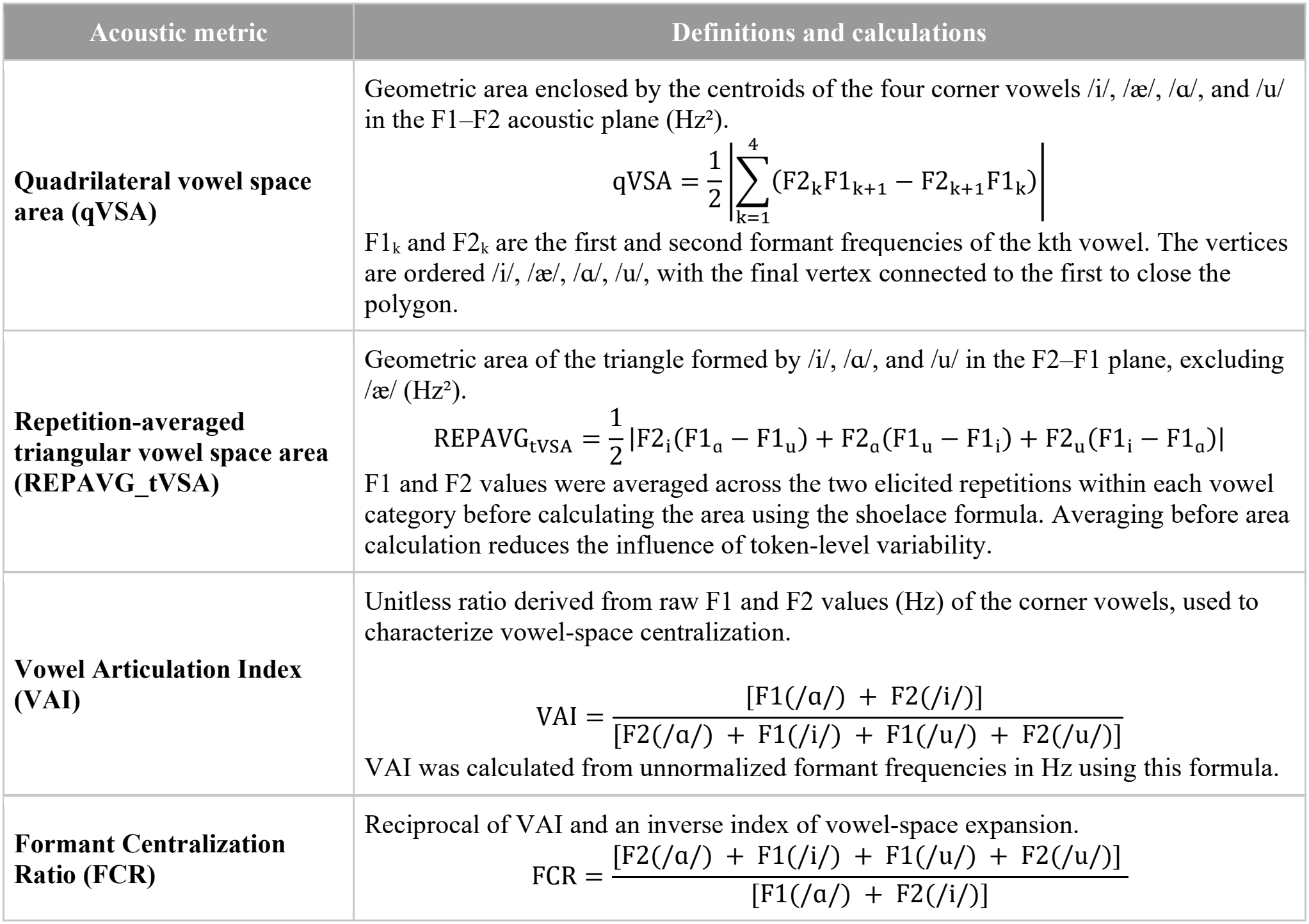
Summary of vowel space metrics.

| **Acoustic metric** | **Definitions and calculations** |
|---|---|
| **Quadrilateral vowel space area (qVSA)** | Geometric area enclosed by the centroids of the four corner vowels /i/, /æ/, /ɑ/, and /u/ in the F1–F2 acoustic plane (Hz²).<br>$\mathrm{qVSA} = \frac{1}{2}\left\|\sum_{\mathrm{k}=1}^{4}(\mathrm{F2_k F1_{k+1}} - \mathrm{F2_{k+1} F1_k})\right\|$<br>F1<sub>k</sub> and F2<sub>k</sub> are the first and second formant frequencies of the kth vowel. The vertices are ordered /i/, /æ/, /ɑ/, /u/, with the final vertex connected to the first to close the polygon. |
| **Repetition-averaged triangular vowel space area (REPAVG_tVSA)** | Geometric area of the triangle formed by /i/, /ɑ/, and /u/ in the F2–F1 plane, excluding /æ/ (Hz²).<br>$\mathrm{REPAVG_{tVSA}} = \frac{1}{2}\|\mathrm{F2_i}(\mathrm{F1_ɑ} - \mathrm{F1_u}) + \mathrm{F2_ɑ}(\mathrm{F1_u} - \mathrm{F1_i}) + \mathrm{F2_u}(\mathrm{F1_i} - \mathrm{F1_ɑ})\|$<br>F1 and F2 values were averaged across the two elicited repetitions within each vowel category before calculating the area using the shoelace formula. Averaging before area calculation reduces the influence of token-level variability. |
| **Vowel Articulation Index (VAI)** | Unitless ratio derived from raw F1 and F2 values (Hz) of the corner vowels, used to characterize vowel-space centralization.<br>$\mathrm{VAI} = \frac{[\mathrm{F1(/ɑ/)} + \mathrm{F2(/i/)}]}{[\mathrm{F2(/ɑ/)} + \mathrm{F1(/i/)} + \mathrm{F1(/u/)} + \mathrm{F2(/u/)}]}$<br>VAI was calculated from unnormalized formant frequencies in Hz using this formula. |
| **Formant Centralization Ratio (FCR)** | Reciprocal of VAI and an inverse index of vowel-space expansion.<br>$\mathrm{FCR} = \frac{[\mathrm{F2(/ɑ/)} + \mathrm{F1(/i/)} + \mathrm{F1(/u/)} + \mathrm{F2(/u/)}]}{[\mathrm{F1(/ɑ/)} + \mathrm{F2(/i/)}]}$ |

Mean vowel duration provided a temporal measure of vowel production. Each target vowel was manually segmented in Praat (Boersma & Weenink, version 6.4.44), and its boundaries were refined using an automated energy-based procedure. For each token, duration was measured in milliseconds between the refined segment boundaries, and formant frequencies were estimated from the steady-state portion of the same segment. For each participant, DUR_mean was calculated as the mean duration across all valid productions of /i/, /æ/, /ɑ/, and /u/ from the two repetitions.

### 2.4 Acoustic analysis

First- and second-formant frequencies (F1 and F2) were extracted from each vowel token using the Burg linear predictive coding algorithm implemented in a custom MATLAB script. Formant estimates were obtained at the steady state of each vowel to represent its steady-state portion. Formant ceilings were set at 5,500 Hz for female speakers and 5,000 Hz for male speakers. All formant tracks were visually inspected, and tokens with unreliable formant estimates were excluded from analysis.

Tokens shorter than 20 ms or with formant estimates outside vowel-specific plausibility ranges were excluded. For each participant and vowel category, participant-level mean F1 and F2 values were computed across the two elicited repetitions. These mean values were used to calculate REPAVG_tVSA. Because the corner-vowel formant values were averaged across repetitions before the area was computed, REPAVG_tVSA does not depend on a single selected repetition. Vowel-space areas are reported in 10⁵ Hz².

### 2.5 Statistical analysis

All statistical analyses were conducted in MATLAB (Version 25.2, R2025b; The MathWorks Inc., Natick, MA, USA), with *p* < .05 used as a nominal threshold for exploratory comparisons. Descriptive statistics were calculated for participant characteristics and each acoustic outcome. Between-group differences in demographic and cognitive characteristics were assessed using two-sided Welch’s t tests for continuous variables and a chi-square test for sex distribution.

To characterize vowel-specific patterns, F1, F2, and duration were summarized for each of the four corner vowels (/i/, /æ/, /ɑ/, and /u/) by *APOE*-ε4 carrier status. For each outcome, a separate mixed-design ANOVA was conducted with carrier status as the between-participant factor and vowel as the within-participant factor. The main effects of carrier status and vowel and the carrier status × vowel interaction were tested in each model. Age- and sex-adjusted differences in duration between carriers and noncarriers were also estimated for each vowel using analysis of covariance (ANCOVA). The Benjamini–Hochberg procedure was applied to control the false discovery rate (FDR) across the four vowel-specific ANCOVA *p* values for duration (Table 3).

Because several acoustic measures showed right-skewed distributions and unequal variances between groups, unadjusted group differences in the five global acoustic outcomes (qVSA, REPAVG_tVSA, VAI, FCR, and mean vowel duration) were assessed using two-sided Mann–Whitney U tests. The magnitude and direction of unadjusted group differences were quantified using Cohen’s d, calculated as the mean in ε4 carriers minus the mean in noncarriers, divided by the pooled standard deviation. To account for potential effects of age and sex, a separate ANCOVA was fitted for each global outcome, with *APOE*-ε4 carrier status as the group factor and age and sex as covariates. For each global outcome, the unadjusted Mann–Whitney U test *p* value, Cohen’s *d*, the age- and sex-adjusted group difference with its 95% confidence interval, and the ANCOVA *p* value for carrier status are reported in Table 4. Adjusted differences were expressed as ε4 carriers minus noncarriers. The five ANCOVA *p* values for the global outcomes were treated as a separate family for FDR correction using the Benjamini–Hochberg procedure. The resulting *q* values are reported alongside the nominal *p* values.

### 2.6 Machine learning classification

Support vector machines (SVMs) with a radial basis function (RBF) kernel were trained to distinguish *APOE*-ε4 carriers from noncarriers at the participant level. Acoustic predictors were restricted to five global measures (qVSA, REPAVG_tVSA, VAI, FCR, and mean vowel duration) to capture vowel-space organization and overall timing while limiting the number of candidate predictors relative to the sample size. Including vowel-specific F1, F2, and duration for all four vowels would have added 12 predictors derived from the same recordings. Three models were evaluated using demographic variables alone (age, sex, and education), acoustic measures alone, or both sets of predictors. Performance was estimated with leave-one-out cross-validation (LOOCV). In each of the 89 iterations, one participant was held out as the test case and the model was fit on the remaining 88 participants. Imputation values, feature rankings, and standardization parameters were derived exclusively from the training participants in each fold. Missing values were replaced by training-fold medians. Features were first ranked by a composite association score with carrier status (|ρ_Spearman| + 0.5·|r_Pearson|). Features were then pruned for redundancy by discarding the lower-ranked member of any pair with |r| > 0.85, and up to four of the highest-ranked remaining features were retained. Features were z-scored using training-fold parameters. The box constraint was fixed at 1, and the kernel scale was estimated automatically within each training fold (random seed = 11). No further hyperparameter tuning was performed. Balanced class weights were applied. Discrimination was quantified using the area under the receiver operating characteristic curve (AUC), calculated from the held-out SVM scores. Given the unequal group sizes (27 carriers and 62 noncarriers), balanced accuracy, defined as the mean of sensitivity and specificity, was reported as the primary threshold-dependent metric. Sensitivity, specificity, and balanced accuracy were calculated using the default SVM decision threshold, with scores greater than zero classified as ε4 carriers. For each model, a 95% confidence interval for the AUC was estimated by resampling participants with replacement 2,000 times. Each participant’s observed carrier status was paired with the original held-out SVM score, and the AUC was recalculated in each bootstrap sample. Statistical significance was assessed with a permutation test (1,000 label permutations), in which the full pipeline, including feature selection, was repeated for each permutation. The permutation *p* value was calculated as (b + 1)/1,001, where b was the number of permutations yielding an AUC at least as large as the observed AUC. For the acoustic-only and combined models, Shapley additive explanations (SHAP) values were calculated for each held-out participant’s ε4-carrier decision score using the SVM trained on the remaining participants. Each feature’s contribution was summarized by its mean absolute SHAP value across held-out participants.

## 3 Results

### 3.1 Participant characteristics

Participant demographic and clinical characteristics by *APOE*-ε4 carrier status are presented in Table 2. The analytic sample comprised 89 cognitively unimpaired older adults, including 62 *APOE*-ε4 noncarriers and 27 APOE-ε4 carriers. The proportion of female participants was similar between groups (ε4−: 35/62, 56.45%; ε4+: 16/27, 59.26%; *p* = .806). *APOE*-ε4 carriers were younger on average than noncarriers (age: 67.44 ± 5.42 vs. 72.06 ± 7.11 years) and this difference was statistically significant (*p* = .001). Years of education did not differ significantly between carriers and noncarriers (16.11 ± 2.38 vs. 17.10 ± 1.96 years; *p* = .065).

**Table 2.** Demographic and clinical characteristics by *APOE*-ε4 carrier status.

| **Characteristics** | **All participants<br>(n = 89)** | ***APOE*-ε4−<br>(n = 62)** | ***APOE*-ε4+<br>(n = 27)** | ***p* value** |
|---|---|---|---|---|
| Female, n (%) | 51 (57.30) | 35 (56.45) | 16 (59.26) | .806† |
| Age, years, mean (SD) | 70.66 (6.95) | 72.06 (7.11) | 67.44 (5.42) | .001‡ |
| Total years of education, mean (SD) | 16.80 (2.13) | 17.10 (1.96) | 16.11 (2.38) | .065‡ |
| MMSE, mean (SD) | 29.27 (1.08) | 29.19 (1.16) | 29.44 (0.89) | .271‡ |
| MoCA, mean (SD) | 27.03 (2.28) | 26.84 (2.46) | 27.48 (1.74) | .165‡ |

MMSE: mini-mental state examination; MoCA: Montreal cognitive assessment; SD: standard deviation; *APOE*: apolipoprotein E; † Chi-square test; t-test

Global cognitive performance was assessed using the MMSE and MoCA. MMSE scores did not differ significantly between ε4 carriers and noncarriers (ε4+: 29.44 ± 0.89 vs. ε4−: 29.19 ± 1.16; *p* = .271). Similarly, MoCA scores were comparable between groups (ε4+: 27.48 ± 1.74 vs. ε4−: 26.84 ± 2.46; *p* = .165). Overall, no statistically significant group differences were observed in sex distribution, years of education, or global cognitive scores; however, *APOE*-ε4 carriers were younger than noncarriers.

### 3.2 *APOE*-ε4-related group differences in vowel acoustic features

Table 3 presents first formant frequency (F1, Hz), second formant frequency (F2, Hz), and duration (ms) for each of the four corner vowels by *APOE*-ε4 carrier status. No vowel-specific group difference in F1 or F2 reached nominal significance in either the unadjusted or the age- and sex-adjusted analyses. Mean vowel duration was shorter in *APOE*-ε4 carriers than in noncarriers for all four vowels (carrier and noncarrier means, respectively, were 123.4 and 139.8 ms for /i/, 170.8 and 174.4 ms for /æ/, 161.9 and 172.8 ms for /ɑ/, and 116.7 and 130.7 ms for /u/). The duration differences reached nominal significance for /i/ (*p* = .016) and /u/ (*p* = .049) in unadjusted analyses. After adjustment for age, sex, and education, only /i/ duration remained nominally shorter in carriers (adjusted mean difference, −15.9 ms, 95% CI −29.8 to −2.0 ms, p = .025). None of the vowel-specific comparisons survived FDR correction across the four vowels within each outcome (all *q* ≥ .101).

**Table 3.**
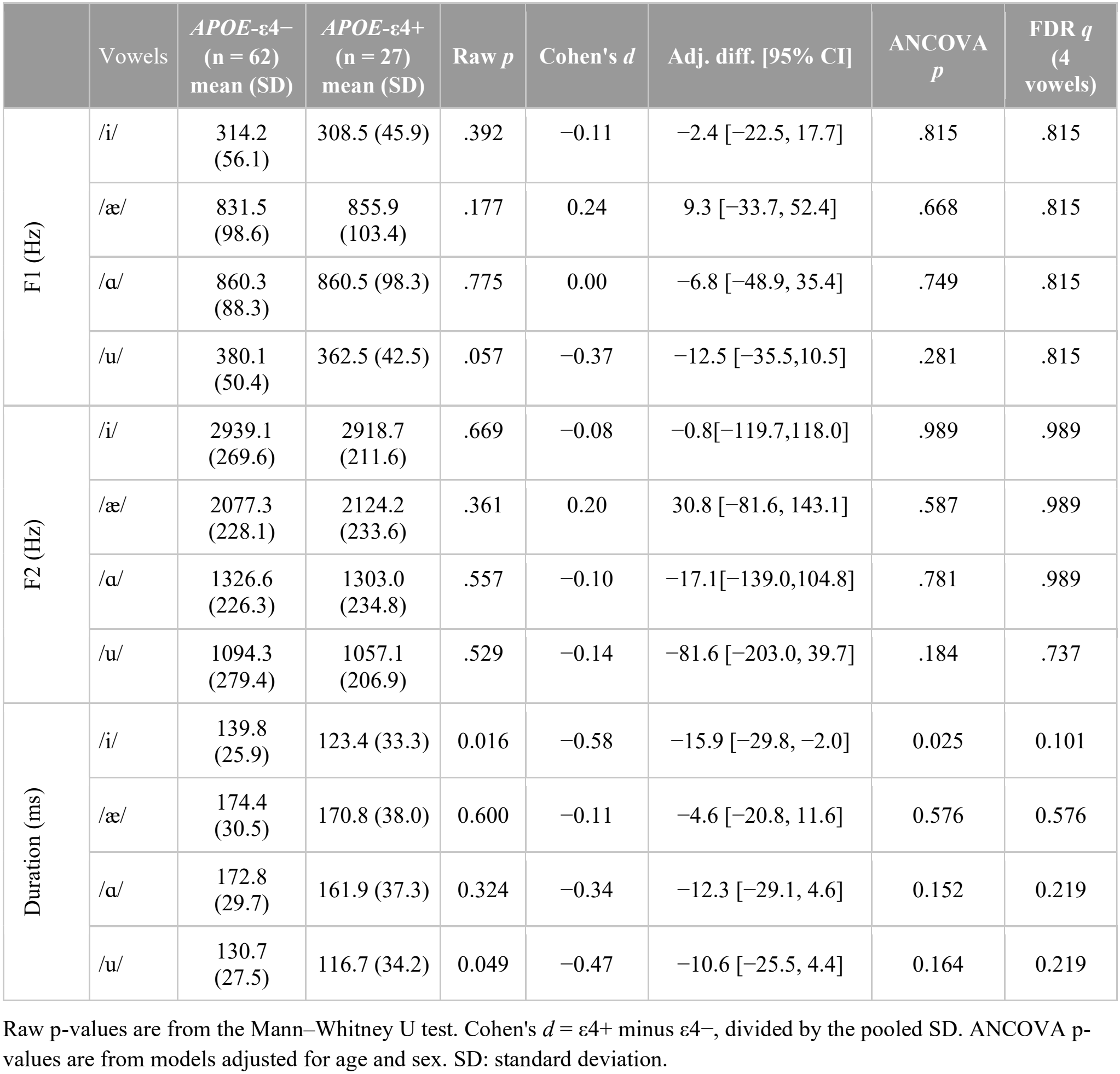
Vowel-specific formant frequencies and durations by APOE ε4 carrier status and results of mixed-design ANOVAs.

Among the global measures (Table 4), qVSA, representing the four-vowel configuration (/i/, /æ/, /ɑ/, and /u/), was larger in carriers than in noncarriers (6.49 ± 0.72 vs. 6.00 ± 1.12 × 10⁵ Hz², *p* = .032, *d* = 0.48), but this difference did not remain significant after adjustment for age, sex, and education (ANCOVA *p* = .162). REPAVG_tVSA, representing the three-vowel configuration (/i/, /ɑ/, and /u/), was also larger in carriers (4.92 ± 1.35 vs. 4.29 ± 1.26 × 10⁵ Hz², *p* = .047, *d* = 0.50). The adjusted group difference was 0.63 × 10⁵ Hz² and remained nominally significant (*p* = .048, Figure 1A). Neither VAI (1.26 ± 0.13 vs. 1.24 ± 0.17, *p* = .679) nor FCR (0.80 ± 0.08 vs. 0.82 ± 0.12, *p* = .679) showed a statistically significant group difference in unadjusted or age- and sex-adjusted analyses. Mean vowel duration across the four corner-vowel categories was shorter in carriers than in noncarriers (142.70 ± 33.5 vs. 156.20 ± 23.9 ms, *p* = .027, *d* = −0.50). The adjusted group difference was −13.1 ms and remained nominally significant (*p* = .049, Figure 1B). None of the five global outcomes survived FDR correction (both *q* = .122 for REPAVG_tVSA and mean vowel duration).

**Figure 1.**
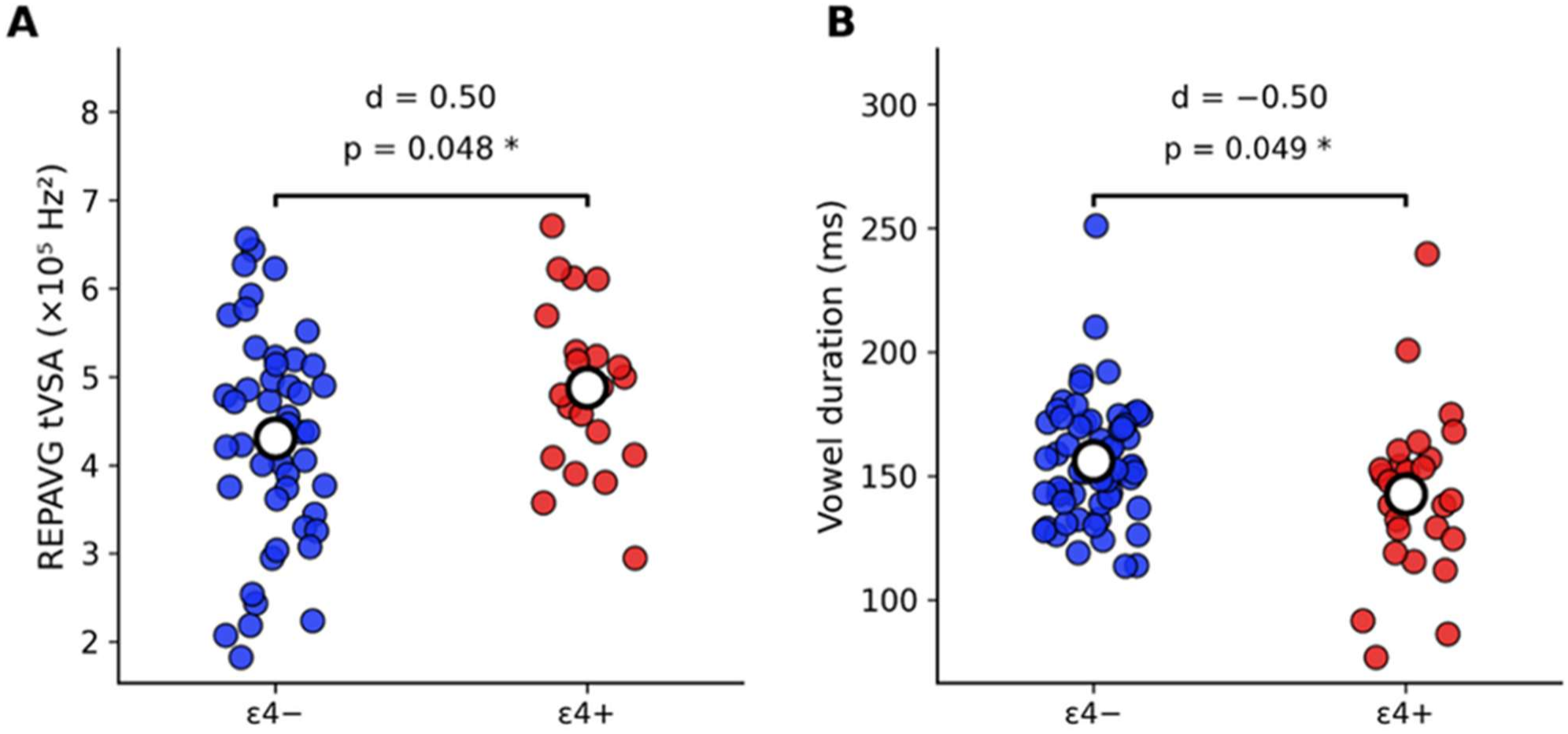
*APOE*-ε4 Status–Related Differences in Vowel Space Area and Vowel Duration. Panels show (A) the repetition-averaged triangular vowel space area (REPAVG_tVSA), (B) vowel duration, for *APOE*-ε4 noncarriers (ε4−, blue) and carriers (ε4 +, red) in the full sample. Colored points represent individual participants, and open circles represent group means. Cohen’s d (ε4 + minus ε4−) and the exact p value from ANCOVA adjusted for age and sex are shown above each comparison.

**Table 4.** Global vowel space measures and vowel duration by *APOE*-ε4 carrier status.

| **Acoustic measures** | ***APOE*-ε4−<br>(n = 62)<br>Mean (SD)** | ***APOE*-ε4+<br>(n = 27)<br>Mean (SD)** | **Raw *p*** | **Cohen's *d*** | **Adj. diff. [95% CI]** | **ANCOVA, *p*** | **FDR *q*** |
|---|---|---|---|---|---|---|---|
| **Global vowel space** |  |  |  |  |  |  |  |
| qVSA<br>(×10<sup>5</sup> Hz<sup>2</sup>) | 6.00 (1.12) | 6.49 (0.72) | .032 | 0.48 | 0.37 [−0.150, 0.890] | .162 | .270 |
| REPAVG_tVSA<br>(×10<sup>5</sup> Hz<sup>2</sup>) | 4.29 (1.26) | 4.92 (1.35) | .047 | 0.50 | 0.63 [0.006, 1.260] | .048 | .122 |
| VAI | 1.24 (0.17) | 1.26 (0.13) | .679 | 0.08 | 0.03 [−0.049, 0.102] | .489 | .489 |
| FCR | 0.82 (0.12) | 0.80 (0.08) | .679 | −0.15 | −0.02 [−0.075, 0.028] | .371 | .464 |
| **Timing** |  |  |  |  |  |  |  |
| Vowel duration (ms) | 156.20 (23.90) | 142.70 (33.50) | .027 | −0.50 | −13.10 [−26.300, -0.050] | .049 | .122 |

SD: standard deviation.

Figure 2 shows the group-level configuration of the four corner vowels (/i/, /æ/, /ɑ/, and /u/) in the F1–F2 plane for *APOE*-ε4 carriers and noncarriers.

**Figure 2.**
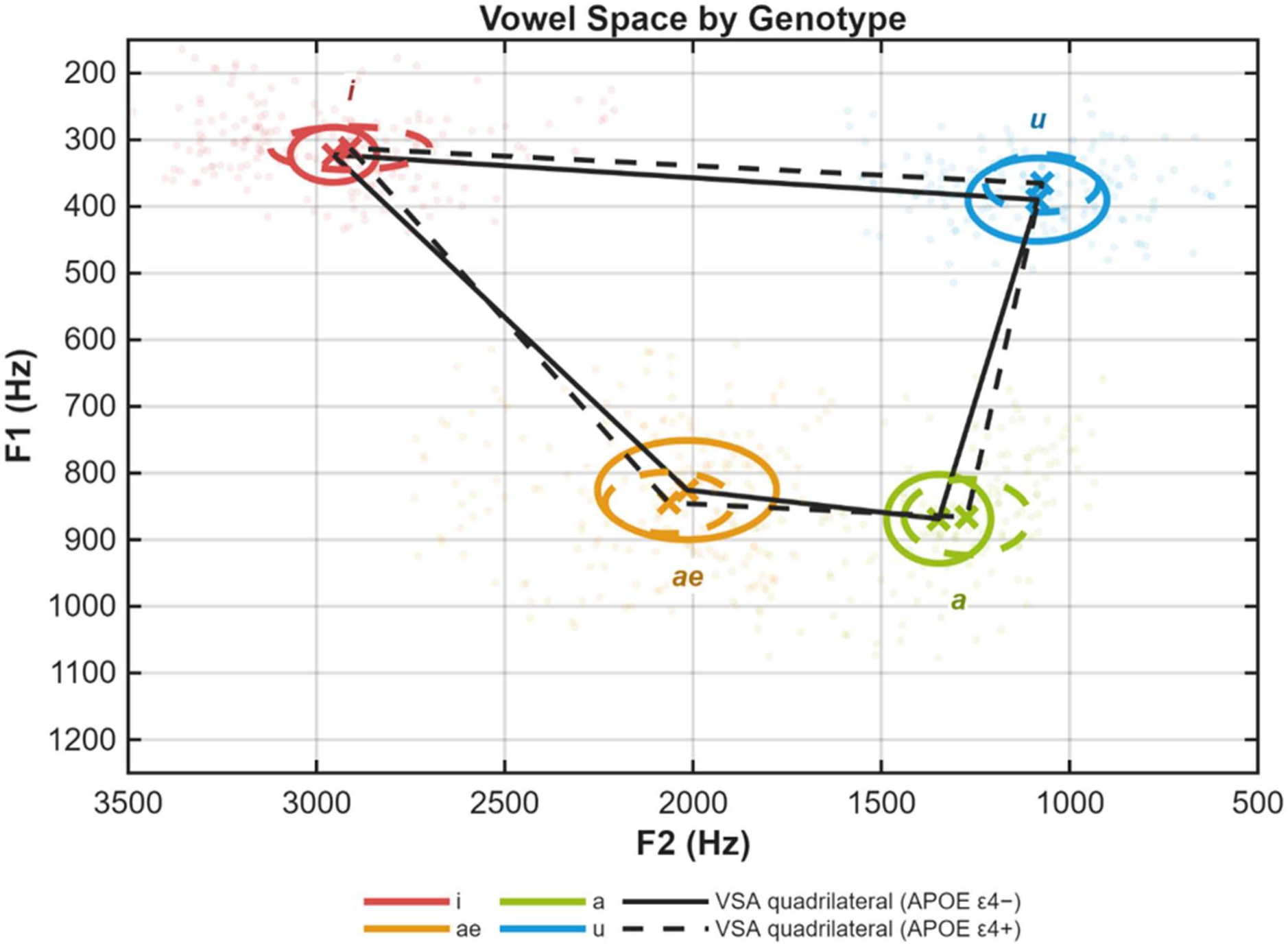
Quadrilateral Vowel Space Configuration by *APOE*-ε4 Carrier Status. Vowel space distributions for the corner vowels /i/, /æ/, /ɑ/, and /u/ are shown for *APOE*-ε4 carriers and noncarriers based on first (F1) and second (F2) formant frequencies. Colored points represent individual vowel productions, and × symbols indicate group-level vowel centroids. Ellipses illustrate the distribution of vowel productions around each centroid. The quadrilaterals connect the group-level corner-vowel centroids and visualize the four-vowel configurations underlying quadrilateral vowel space area (qVSA). The solid black quadrilateral represents the configuration for the *APOE*-ε4- group, whereas the dashed black quadrilateral represents the configuration for the *APOE*-ε4+ group. F1 and F2 axes are reversed following conventional vowel-space plotting.

### 3.3 Machine-learning classification results

Under leave-one-out cross-validation, the highest observed AUC was obtained with the combined RBF-SVM, in which age, sex, education, and the five global acoustic measures were included as candidate predictors (Figure 3). The AUC was 0.725 (95% CI, 0.591–0.839, permutation *p* = .003), with a balanced accuracy of 0.671, a sensitivity of 0.682, and a specificity of 0.660. The acoustic-only model yielded an AUC of 0.670 (95% CI, 0.516–0.805, permutation *p* = .039), with a balanced accuracy of 0.601, a sensitivity of 0.636, and a specificity of 0.566. For the demographics-only model, the observed AUC of 0.580 did not reach statistical significance in the permutation test (95% CI, 0.428–0.722, permutation *p* = .201). Balanced accuracy was 0.541, sensitivity was 0.591, and specificity was 0.491. In both the combined and acoustic-only models, qVSA and mean vowel duration were selected in all 89 training folds, and REPAVG_tVSA was selected in 88 folds. Age was also selected in all 89 folds of the combined model. For the combined model, age had the largest mean absolute SHAP value across held-out participants, followed by qVSA, mean vowel duration, and REPAVG_tVSA (Figure 4A). Younger age, larger vowel-space areas, and shorter mean vowel duration generally shifted the SVM decision score toward *APOE*-ε4 carrier classification. In the acoustic-only model, qVSA was the largest contributor, followed by mean vowel duration, FCR, and REPAVG_tVSA (Figure 4B).

**Figure 3.**
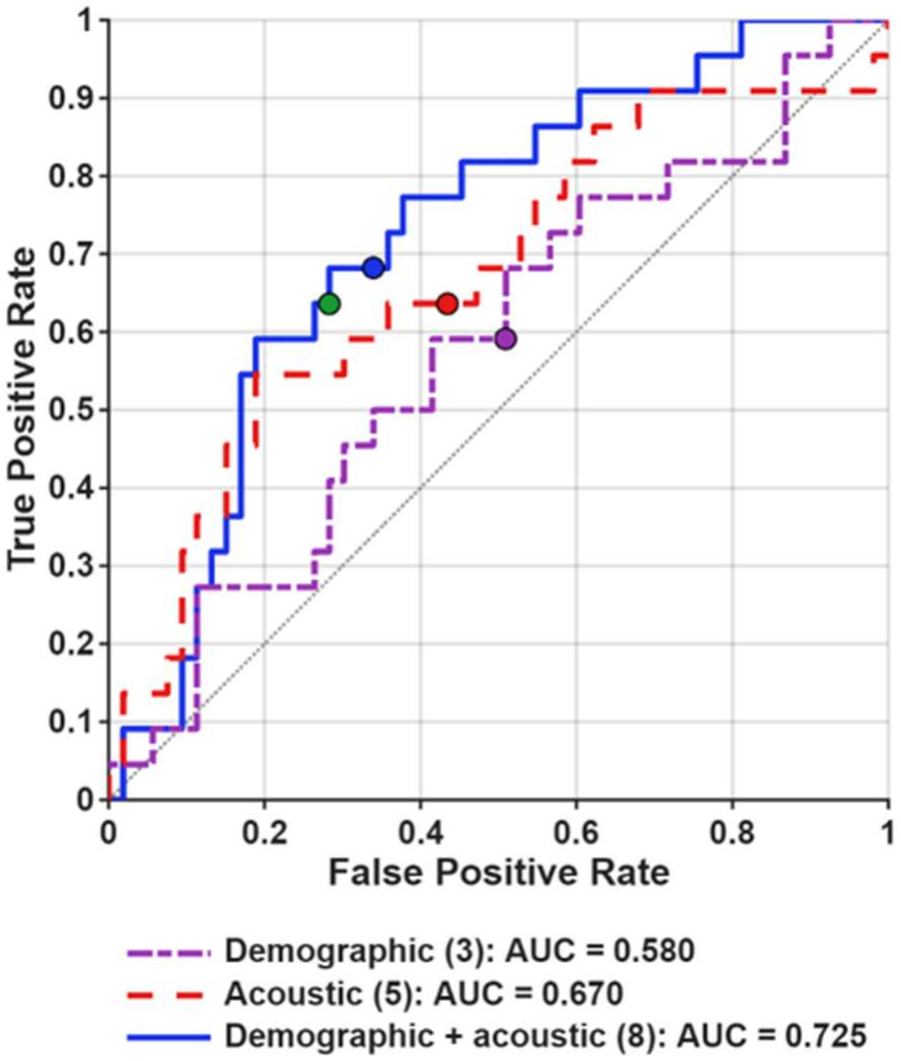
RBF-SVM Models. RBF-SVM using sex, age, education, and the five acoustic measures (blue; AUC = 0.725), the five acoustic measures alone (red; AUC = 0.670), and sex, education, and age (purple; AUC = 0.580) to classify *APOE*-ε4 carrier status. The dashed line indicates chance. Filled circles mark the sensitivity and specificity at the default decision threshold (0).

**Figure 4.**
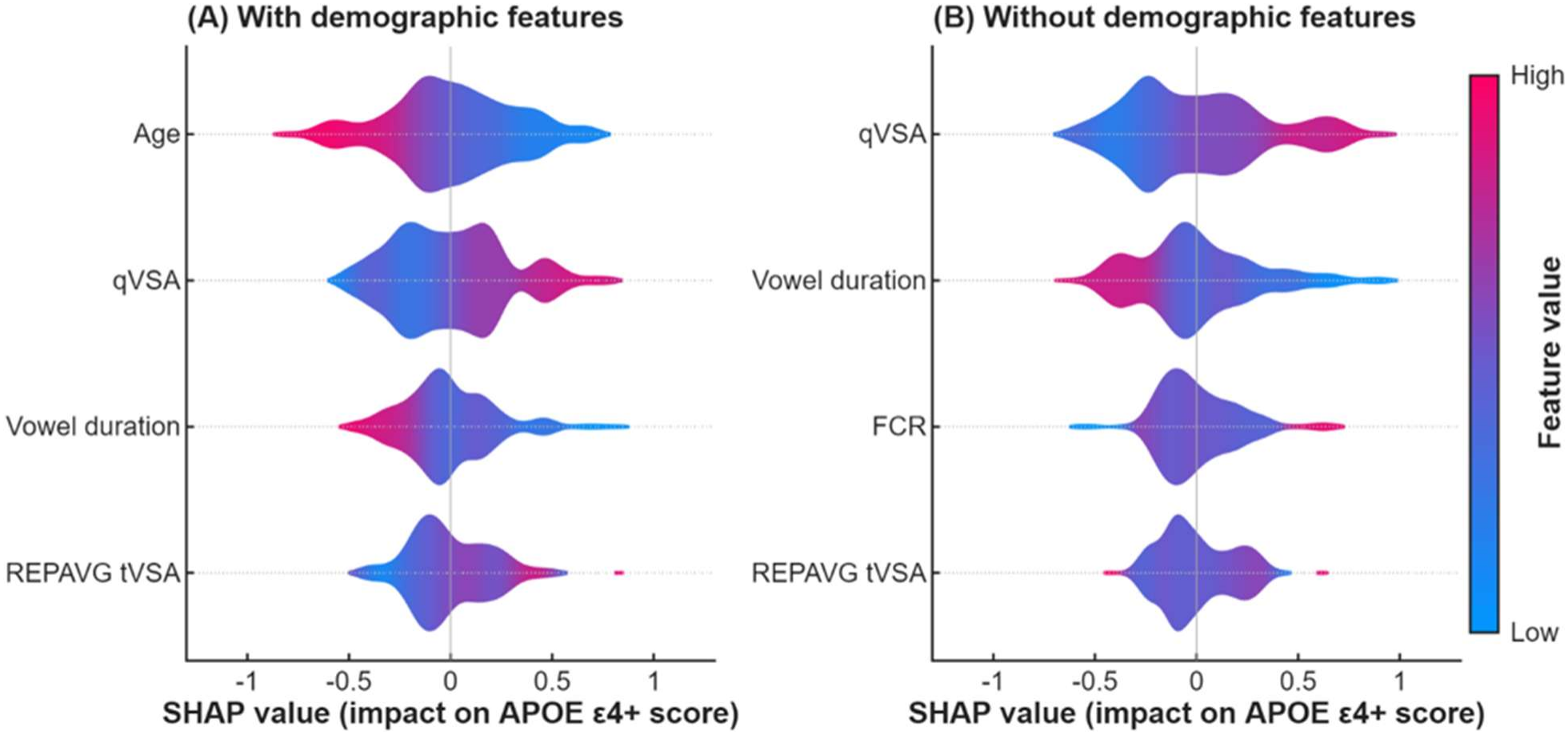
RBF-SVM Model Interpretability Using SHapley Additive exPlanations (SHAP). (A) Model including demographic variables (age, sex, and education) and acoustic measures. (B) Model including acoustic measures only. Each violin shows the distribution of SHAP values across participants; color indicates the feature value (blue, low; red, high). Positive SHAP values increase the SVM decision score toward *APOE*-ε4 carrier classification.

## 4 Discussion

This exploratory study examined vowel production in cognitively unimpaired *APOE*-ε4 carriers and noncarriers using a controlled, remotely administered carrier-phrase task. After adjustment for age, sex, and education, carriers showed nominally larger repetition-averaged triangular vowel space area and shorter mean vowel duration than noncarriers, opposite to our hypotheses derived from findings in symptomatic populations. Neither association survived FDR correction across the five global acoustic outcomes, and no significant group differences were detected in the vowel articulation index or formant centralization ratio. In a separate exploratory classification analysis, acoustic measures alone provided modest discrimination of carrier status under leave-one-out cross-validation (AUC = 0.670). The combined model, which included acoustic measures and demographic variables as candidate predictors, had the highest observed AUC (0.725), compared with 0.580 for demographics alone; however, the incremental contribution of acoustic measures beyond demographics remains uncertain. Overall, these findings identify vowel-space organization and production timing as candidate dimensions for further investigation rather than establishing a reproducible acoustic signature of *APOE*-ε4 allele carriage. Independent replication and biomarker-informed longitudinal studies are needed to determine whether these patterns reflect stable genotype-associated variation or relate to ADNC and subsequent cognitive change.

### 4.1 Differences in global vowel-space organization

Carriers had a nominally larger REPAVG_tVSA than noncarriers, opposite to the hypothesized contraction of vowel space. The age- and sex-adjusted difference was 0.63 × 10⁵ Hz² (95% CI, 0.006–1.260 × 10⁵ Hz², *p* = .048), although the association did not survive FDR correction (*q* = .122). qVSA was also larger in carriers before covariate adjustment, but its adjusted group difference was not statistically significant. Neither VAI nor FCR differed significantly between groups.

REPAVG_tVSA describes the area enclosed by the repetition-averaged /i/, /ɑ/, and /u/ formant coordinates. In the vowel-specific analyses, no carrier–noncarrier difference in F1 or F2 reached nominal significance for any of the four vowels (Table 3). Because triangular area depends on the relative positions of the three vowels in the F1–F2 plane, shifts in one or more vowels can enlarge the triangle without increasing the distance between every vowel pair. Examining pairwise F1–F2 distances within participants could help identify which vowel contrasts contributed to the larger observed area. Direct comparison with qVSA is further limited by differences in both vowel composition and repetition handling. REPAVG_tVSA used repetition-averaged formants, whereas qVSA included /æ/ and used a single selected repetition. Calculating both areas from the same repetition-averaged formants would help clarify how inclusion of /æ/ influences the estimated group difference. Whether the association with carrier status differs between the two area measures would require a direct statistical comparison.

One possible interpretation is that *APOE*-ε4 carriers adjust their articulatory movements in ways that help preserve speech performance. A larger acoustic vowel space alone, however, cannot establish either greater articulatory excursion or a functional benefit. In our surface electromyography study, *APOE*-ε4 carriers showed descriptive patterns consistent with increased motor unit recruitment and synchronization while speech intelligibility and speaking rate were preserved (Eshghi et al., 2026). Although the genotype effects were not statistically significant, these observations suggest that altered neuromuscular recruitment may accompany maintained speech performance. In our kinematic study, *APOE*-ε4 carriers similarly showed a descriptively larger pre-interference lip movement range and shorter movement durations during a color-word interference task (Dadgostar et al., 2025). These nonsignificant but directionally consistent findings provide a spatial–temporal parallel to the larger triangular vowel space and shorter vowel durations observed here. Importantly, carriers also showed less task-related modulation of movement range, suggesting that expanded baseline movements may coexist with reduced flexibility under increased cognitive demands. These physiological and acoustic observations motivate a hypothesis of altered recruitment and articulatory scaling, potentially serving an adaptive role before overt impairment. This cross-modal evidence is also consistent with neuroimaging observations of altered or additional neural recruitment in cognitively unimpaired carriers (Wishart et al., 2006; Dennis et al., 2010; Scheller et al., 2017, 2018; Cacciaglia et al., 2023). These findings provide a rationale for testing whether expanded vowel-space organization reflects an adaptive response that helps sustain speech performance.

A relevant conceptual parallel comes from ALS before overt speech symptoms emerge. We previously found that individuals with ALS with preserved habitual speaking rate and intelligibility produced larger and faster articulatory movements than healthy controls during a standard alternating motion rate task (Eshghi et al., 2019). We proposed that increased jaw movement might compensate for emerging tongue weakness. These participants also showed reduced adaptation when task demands increased, illustrating how expanded movements and limited motor flexibility can coexist early in bulbar involvement. Although articulatory excursions and acoustic vowel-space area are distinct measures, this evidence supports the possibility that early speech-motor changes may involve expansion rather than contraction.

The direction of the triangular vowel-space finding differs from the reductions reported in some symptomatic motor speech disorders (Sapir et al., 2011; Mefferd and Dietrich, 2020; Skrabal et al., 2022; Teplansky et al., 2023) and during spontaneous speech in English speakers with symptomatic? AD (Shamei et al., 2023). However, it should be noted that differences in clinical status and task demands limit comparisons across these studies, and *APOE*-ε4 carriage alone does not equal presence of ADNC cross-sectionally.

### 4.2 Complementary global and vowel-specific acoustic measures

Area- and ratio-based measures capture complementary properties of vowel-space organization. REPAVG_tVSA and qVSA quantify geometric areas, whereas VAI and FCR summarize specific relationships among corner-vowel formants. Because VAI and FCR are reciprocals, they describe the same centralization relationship on inverse scales. Neither showed a statistically significant group difference, indicating that the exploratory area finding was not accompanied by detectable differences in these indices of vowel centralization.

The distinction can be illustrated by considering a uniform proportional increase in F1 and F2 across all corner vowels. Such an increase would enlarge the area enclosed by the vowel coordinates while preserving the formant ratios used to calculate VAI and FCR. In the present study, the adjusted group difference reached nominal significance only for triangular areas among the four global vowel-space measures. At the vowel level, no F1 or F2 difference reached nominal significance (Table 3).

These findings leave open which vowel contrasts contributed to the observed area difference. More repetitions per vowel would also allow within-speaker variability to be examined alongside vowel separation, both of which are relevant to interpreting acoustic distinctiveness.

Considering vowel-space measures alongside duration extends this interpretation from spatial organization to production timing. The combination of larger triangular vowel space and shorter vowels raises the possibility of an altered spatial–temporal production strategy in carriers. In our previous kinematic study, carriers also showed a descriptively larger lip movement range and shorter movement duration before interference (Dadgostar et al., 2025), providing a potential parallel to the spatial expansion and shorter vowel durations observed here. However, group-level differences do not establish that participants with larger vowel spaces also produced shorter vowels. Participant-level analyses accounting for carrier status, age, and sex could assess whether spatial expansion and shorter duration form a correlated acoustic pattern or reflect separate associations.

### 4.3 Temporal characteristics of vowel production in *APOE*-ε4 carriers

Mean vowel duration across the four corner vowels was nominally shorter in *APOE*-ε4 carriers than in noncarriers. The age- and sex-adjusted difference was −13.1 ms (95% CI, −26.3 to −0.05 ms, *p* = .049), but this association did not survive FDR correction (*q* = .122). The direction was consistent across all four vowels and the largest adjusted difference was observed for /i/ (−15.9 ms, 95% CI, −29.8 to −2.0 ms). This was the only vowel-specific duration difference to reach nominal significance after covariate adjustment (*p* = .025), and it did not survive correction across the four vowels (*q* = .101). The direction contrasts with longer vowel durations reported during spontaneous speech in progressive nonfluent aphasia (Jarrold et al., 2014) and during reading in MCI (Jarrold et al., 2014; Themistocleous et al., 2018a), although differences in clinical status and elicitation context limit direct comparison. One possible interpretation is that shorter vowels reflect faster or more efficient articulatory timing, which would be consistent with the compensatory-scaling hypothesis outlined above. Shorter durations alongside a larger triangular vowel space may indicate altered articulatory timing and scaling. This would parallel the shorter pre-interference lip movement durations in carriers in our kinematic study (Dadgostar et al., 2025). However, a compensatory role for shorter vowels is speculative. Compensation in the speech-motor literature is usually described as slower, more deliberate, or larger movements, and faster speech is more often linked to reduced articulatory precision (Ackermann and Ziegler, 1991). Speaking rate and age-related variation could also account for the pattern. In our surface electromyography cohort, carriers’ mean speaking rate was nominally higher than that of noncarriers (190.2 vs 182.1, *p* = .346; (Eshghi et al., 2026)). That cohort was different and the difference was nonsignificant, but it illustrates why rate is a plausible contributor to the duration finding. Speaking rate and functional outcomes were not modeled here, so these interpretations cannot be distinguished. Future studies should use rate-normalized duration measures, such as the vowel-to-carrier-phrase duration ratio.

### 4.4 Classification of *APOE*-ε4 carrier status

The exploratory classification analysis showed that vowel-acoustic measures provide modest discrimination of *APOE*-ε4 carrier status within this cohort. Under leave-one-out cross-validation, the acoustic-only model yielded an AUC of 0.670 (95% CI, 0.516–0.805, permutation *p* = .039). The combined model, which included age, sex, and education alongside the acoustic measures as candidate predictors, had the highest observed AUC (0.725, 95% CI, 0.591–0.839, permutation *p* = .003). The demographics-only model yielded an AUC of 0.580 (95% CI, 0.428–0.722, permutation *p* = .201). The permutation tests evaluated each model separately, so the incremental contribution of acoustic measures beyond demographics remains uncertain.

This finding complements previous work using broader speech-acoustic feature sets, although differences in participants, tasks, and modeling procedures preclude direct comparison of performance (Tavakoli et al., 2026). The present study suggests that information associated with *APOE*-ε4 carrier status can be detected using a small set of interpretable vowel-space and timing measures extracted from fixed carrier phrases. However, classification of *APOE*-ε4 carrier status is distinct from identifying presence of ADNC, predicting cognitive decline, or establishing clinical utility.

*APOE*-ε4 carriers were younger than noncarriers by an average of 4.6 years. In the combined model, age had the largest mean absolute SHAP value, and younger age generally favored classification as an ε4 carrier (Figure 4A). This pattern is consistent with the age distribution of the study cohort. Age-related differences in vowel production could also have contributed to classification when age was omitted as an explicit predictor. The repeated selection of vowel-space measures and mean vowel duration identifies acoustic organization and timing as candidates for further predictive evaluation. In both models, qVSA and mean vowel duration were selected in all 89 training folds, and REPAVG_tVSA was selected in 88. Their repeated selection indicates that these measures were retained consistently as individual participants were held out.

SHAP analysis provides a complementary description of how the cross-validated models used their selected predictors. Among the acoustic measures, qVSA made the largest average contribution in both models. In the combined model, larger vowel-space areas and shorter mean vowel duration generally shifted the SVM decision score toward carrier classification. In the acoustic-only model, qVSA was followed by mean vowel duration, FCR, and REPAVG_tVSA in mean absolute SHAP importance (Figure 4B). The prominence of qVSA is notable because its group difference was no longer statistically significant after adjustment for age, sex, and education. The adjusted group comparison estimated the mean difference in qVSA between carriers and noncarriers, whereas SHAP quantified how qVSA contributed to individual predictions alongside the other selected measures. qVSA emerged as a candidate predictor of *APOE*-ε4 carrier status in the multivariable classification analysis. However, it remains unclear whether carriers and noncarriers differ in qVSA after adjustment for age, sex, and education.

Because the classification analysis focused on *APOE*-ε4 carrier status, it leaves open whether changes in these acoustic measures over time reflect ADNC or precede cognitive decline. If the measures prove reliable, repeated remote assessments could provide a practical way to track within-person changes in vowel production among individuals with known genetic susceptibility to AD. Longitudinal studies incorporating AD biomarkers and cognitive assessments could then test whether these speech changes track changes in biomarker levels and whether they predict subsequent cognitive decline beyond what is explained by genotype, demographics, and baseline cognition.

### 4.5 Limitations and future directions

Several limitations should be considered when interpreting these findings. First, the cross-sectional design cannot distinguish stable genotype-associated characteristics from evolving ADNC, task-related differences, or other sources of variation. Without molecular or imaging evidence of ADNC, the observed associations cannot be attributed specifically to AD-related biological processes. Longitudinal studies linking repeated speech measurements to biomarkers and cognitive outcomes are needed to establish their biological and clinical significance. Second, the sample included 89 participants, of whom only 27 were *APOE*-ε4 carriers, and carriers were younger than noncarriers. Covariate adjustment addresses measured demographic differences under the model assumptions but does not eliminate residual confounding. Analyses within overlapping age ranges and replication in larger, age-matched, more diverse cohorts would help assess robustness. The noncarrier group consisted exclusively of ε3/ε3 participants, limiting generalization to ε2-containing genotypes. Pooling heterozygous and homozygous ε4 carriers also leaves potential allele-dose differences unresolved. Third, neither the triangular vowel-space area association nor the vowel-duration association survived FDR correction across the five outcomes. These findings should therefore be interpreted as exploratory and warrant replication in an independent sample using prespecified outcomes. The nonsignificant results for the remaining measures should not be interpreted as evidence of equivalence between carriers and noncarriers. Fourth, only two productions were elicited per vowel. REPAVG_tVSA used repetition-averaged formants, whereas qVSA, VAI, and FCR relied on a single selected repetition. This difference in calculation procedures complicates comparisons among the global indices and leaves some measures more dependent on the selected tokens. Steady-state formant measurements also omit within-vowel trajectories. Additional productions, harmonized repetition handling, repeated recording sessions, and assessment of segmentation and extraction reliability are needed to establish measurement stability and test–retest reliability. Fifth, remote recording on personal devices may introduce variation in microphones and recording conditions despite standardized instructions and quality control. Assessing the distribution of recording devices and excluded tokens across groups would help evaluate potential measurement-related differences. The controlled carrier-phrase task facilitates targeted acoustic analysis but does not represent the full demands of spontaneous communication. Future studies should examine generalization across speaking contexts and recording conditions. Finally, classification performance was evaluated internally, without an independent test cohort. The AUC confidence intervals describe uncertainty estimated by resampling the observed held-out scores, rather than by retraining the entire pipeline in each bootstrap sample. Independent evaluation of discrimination, decision thresholds, and incremental information beyond demographic variables is needed before considering individual-level applications. The stability of selected features and SHAP interpretations should also be assessed in independent data, because explanations derived from this cohort may change with the training sample, predictor set, and reference distribution.

## 5 Conclusions

In this exploratory sample of cognitively unimpaired older adults, *APOE*-ε4 carriers showed nominally larger repetition-averaged triangular vowel space area and shorter mean vowel-segment duration after adjustment for age, sex, and education; neither association survived FDR correction. An internally cross-validated classifier provided modest discrimination of carrier status using acoustic measures alone, with the highest observed AUC when demographic variables were included as candidate predictors. The incremental contribution of acoustic measures beyond demographics remains unresolved. These findings support further evaluation of targeted vowel-acoustic measures, but do not establish altered articulatory control, AD-related pathology, or clinical predictive utility. Replication using harmonized acoustic measurements, additional repetitions, and biomarker-informed longitudinal assessment is needed.

## Statements

### Data availability statement

The raw speech recordings collected in this study contain personally identifiable information and therefore cannot be made publicly available due to privacy and ethical considerations. De-identified data consisting of the extracted acoustic features underlying the reported findings can be made available by the corresponding author upon reasonable request.

### Ethics statement

The Mass General Brigham Institutional Review Board approved the study protocol (IRB Protocol Nos. 2025P000136). Recruitment and informed-consent procedures were in accordance with Mass General Brigham institutional policies and applicable Health Insurance Portability and Accountability Act (HIPAA) regulations.

Before the speech data collection session, trained research staff explained the study procedures and experimental tasks, addressed participants’ questions, and reviewed the written informed-consent form with each prospective participant before obtaining a signature. Participants were informed that participation was voluntary and that they could withdraw from the study at any time without penalty or effect on their clinical care. For in-person visits, written informed consent was obtained before study participation. For remote speech visits, participants reviewed and completed electronic informed consent through REDCap before their scheduled session and were provided opportunities to ask questions regarding the study procedures, recording protocol, and consent materials. We obtained electronic informed consent before collecting any remote speech data.

### Author contributions

H.L. contributed to participant enrollment, data collection, audio file trimming, and manuscript preparation. Z.E. contributed to data analysis, statistical methodology, and manuscript preparation. M.D. assisted with data analysis and statistical methodology. A.S. provided clinical expertise in participant characterization, including neurological and cognitive eligibility assessments, supported participant enrollment, and critically reviewed the manuscript. B.D.R. supported data collection, contributed to IRB protocol submission and approval, and provided critical review and feedback on the manuscript. K.N. assisted with data collection and data management. M.E. led the study conceptualization and design, contributed to data collection and analysis, interpreted the findings, and led manuscript writing. All authors contributed to the manuscript, reviewed its content, and approved the final submitted version.

### Funding statement

This work was supported by NIH-NIDCD K23DC019179 (PI: Eshghi), the ASHFoundation Clinical Research Grant (PI: Eshghi), a pilot award grant (PI: Eshghi) from the Massachusetts AI and Technology Center for Connected Care in Aging and Alzheimer’s Disease (NIH-NIA P30AG073107 parent award); and NIH-NIA 1R15AG101712-01 (PI: Eshghi).

### Conflict of interest

The authors declare that the research was conducted in the absence of any commercial or financial relationships that could be construed as a potential conflict of interest.

## Notes

### Competing Interest Statement

The authors have declared no competing interest.

### Author Declarations

The Mass General Brigham Institutional Review Board approved the study protocol (IRB Protocol Nos. 2025P000136).

## References

Aamand, R., Rasmussen, P. M., Andersen, K. S., de Paoli, S., Weitzberg, E., Christiansen, M., et al. (2024). Cerebral microvascular changes in healthy carriers of the APOE-ɛ4 Alzheimer’s disease risk gene. PNAS Nexus 3:pgae369. doi: 10.1093/pnasnexus/pgae369

Ackermann, H., and Ziegler, W. (1991). Articulatory deficits in parkinsonian dysarthria: an acoustic analysis. J. Neurol. Neurosurg. Psychiatry 54, 1093–1098. doi: 10.1136/jnnp.54.12.1093.

Bondi, M. W., Edmonds, E. C., Jak, A. J., Clark, L. R., Delano-Wood, L., McDonald, C. R., et al. (2014). Neuropsychological criteria for mild cognitive impairment improves diagnostic precision, biomarker associations, and progression rates. J. Alzheimers Dis. 42, 275–289. doi: 10.3233/JAD-140276

Bretsky, P., Guralnik, J. M., Launer, L., Albert, M., and Seeman, T. E. (2003). The role of APOE-epsilon4 in longitudinal cognitive decline: MacArthur studies of successful aging. Neurology 60, 1077–1081. doi: 10.1212/01.WNL.0000055875.26908.24

Buchman, A. S., Boyle, P. A., Wilson, R. S., Beck, T. L., Kelly, J. F., and Bennett, D. A. (2009). Apolipoprotein E ε4 allele is associated with more rapid motor decline in older persons. Alzheimer Dis. Assoc. Disord. 23, 63–69. doi: 10.1097/WAD.0b013e31818877b5

Cacciaglia, R., Operto, G., Falcón, C., De Echavarri-Gómez, J. M. G., Sánchez-Benavides, G., Brugulat-Serrat, A., et al. (2023). Genotypic effects of APOE-ε4 on resting-state connectivity in cognitively intact individuals support functional brain compensation. Cereb. Cortex 33, 2748–2760. doi: 10.1093/cercor/bhac239

Caverlé, M. W. J., and Vogel, A. P. (2020). Stability, reliability, and sensitivity of acoustic measures of vowel space: a comparison of vowel space area, formant centralization ratio, and vowel articulation index. J. Acoust. Soc. Am. 148, 1436–1444. doi: 10.1121/10.0001931

Cera, M., Bertolucci, P. H. F., Ramos, N. C. do C., de Castro Corrêa, C., Vilela, C. dos R. P., and Ortiz, K. Z. (2024). Articulatory and phonological performance in people with mild cognitive impairment and Alzheimer’s disease: A scoping review. J. Alzheimers Dis. Rep. 8, 1405–1421. doi: 10.1177/25424823241290698

Chen, Y., Jin, H., Chen, J., Li, J., Găman, M. A., and Zou, Z. (2025). The multifaceted roles of apolipoprotein E4 in Alzheimer’s disease pathology and potential therapeutic strategies. Cell Death Discov. 11:312. doi: 10.1038/s41420-025-02600-y

Dadgostar, M., Hanford, L. C., Green, J. R., Richburg, B. D., Cannon, A. T., Barnett, N. V., et al. (2025). Kinematic correlates of early speech motor changes in cognitively intact APOE-ε4 carriers: a preliminary study using a color-word interference task. Front. Neurol. 16:1649729. doi: 10.3389/fneur.2025.1649729

Das, S., Hyman, B. T., and Serrano-Pozo, A. (2026). A critical appraisal of the link between apolipoprotein E and Tau. Curr. Opin. Neurol. 39, 200–209. doi: 10.1097/WCO.0000000000001459

Dennis, N. A., Browndyke, J. N., Stokes, J., Need, A., Burke, J. R., Welsh-Bohmer, K. A., et al. (2010). Temporal lobe functional activity and connectivity in young adult APOE ε4 carriers. Alzheimers Dement. 6, 303–311. doi: 10.1016/j.jalz.2009.07.003

DeSilva, G. S., Upadhyay, P., Manxhari, M., Gopal, D., and Smith, K. M. (2024). Variability in vowel space in Parkinson’s disease: associations with cognitive and motor impairment. J. Speech Lang. Hear. Res. 67, 3566–3578. doi: 10.1044/2024_JSLHR-24-00008

DiBattista, A. M., Heinsinger, N. M., and Rebeck, G. W. (2016). Alzheimer’s disease genetic risk factor APOE-ε4 also affects normal brain function. Curr. Alzheimer Res. 13, 1200–1207. doi: 10.2174/1567205013666160401115127

Eshghi, M., Rong, P., Mefferd, A. S., Stipancic, K. L., Yunusova, Y., and Green, J. R. (2019). “Reduced task adaptation in alternating motion rate tasks as an early marker of bulbar involvement in amyotrophic lateral sclerosis,” in Proceedings of Interspeech 2019 (Graz, Austria: International Speech Communication Association), 4524–4528. doi: 10.21437/Interspeech.2019-2546

Eshghi, M., Rong, P., Dadgostar, M., Shin, H., Richburg, B. D., Barnett, N. V., et al. (2026). Exploratory associations between APOE-ε4 carrier status and facial neuromuscular activity in cognitively intact adults: a cross-sectional surface electromyography study. Front. Neurol. 17:1740391. doi: 10.3389/fneur.2026.1740391

Fortea, J., Pegueroles, J., Alcolea, D., Belbin, O., Dols-Icardo, O., Vaqué-Alcázar, L., et al. (2024). APOE4 homozygosity represents a distinct genetic form of Alzheimer’s disease. Nat. Med. 30, 1284–1291. doi: 10.1038/s41591-024-02931-w

Gharbi-Meliani, A., Dugravot, A., Sabia, S., Regy, M., Fayosse, A., Schnitzler, A., et al. (2021). The association of APOE ε4 with cognitive function over the adult life course and incidence of dementia: 20 years follow-up of the Whitehall II study. Alzheimers Res. Ther. 13:5. doi: 10.1186/s13195-020-00740-0

Haenssler, A. E., Okada, J., Eshghi, M., Clark, A., Iyer, A., Richburg, B. D., et al. (2026). What can vowel acoustics reveal about the communicative participation of people living with ALS? Amyotroph. Lateral Scler. Frontotemporal Degener. 27, 632–640. doi: 10.1080/21678421.2025.2598433

He, K., Li, B., Wang, J., Wang, Y., You, Z., Chen, X., et al. (2024). APOE ε4 is associated with decreased synaptic density in cognitively impaired participants. Alzheimers Dement. 20, 3157–3166. doi: 10.1002/alz.13775

He, P., Zhou, C., Ye, Z., Liu, M., Zhang, Y., Wu, Q., et al. (2023). Walking pace, handgrip strength, age, APOE genotypes, and new-onset dementia: the UK Biobank prospective cohort study. Alzheimers Res. Ther. 15:9. doi: 10.1186/s13195-022-01158-6

Jackson, R. J., Hyman, B. T., and Serrano-Pozo, A. (2024). Multifaceted roles of APOE in Alzheimer disease. Nat. Rev. Neurol. 20, 457–474. doi: 10.1038/s41582-024-00988-2

Jarrold, W., Peintner, B., Wilkins, D., Vergryi, D., Richey, C., Gorno-Tempini, M. L., et al. (2014). “Aided diagnosis of dementia type through computer-based analysis of spontaneous speech,” in Proceedings of the Workshop on Computational Linguistics and Clinical Psychology: From Linguistic Signal to Clinical Reality (Baltimore, MD: Association for Computational Linguistics), 27–37. doi: 10.3115/v1/W14-3204

Kent, R. D., and Kim, Y. J. (2003). Toward an acoustic typology of motor speech disorders. Clin. Linguist. Phon. 17, 427–445. doi: 10.1080/0269920031000086248

Kent, R. D., and Rountrey, C. (2020). What acoustic studies tell us about vowels in developing and disordered speech. Am. J. Speech Lang. Pathol. 29, 1749–1778. doi: 10.1044/2020_AJSLP-19-00178

Kim, J. A., Jang, H., Choi, Y., Min, Y. G., Hong, Y. H., Sung, J. J., et al. (2023). Subclinical articulatory changes of vowel parameters in Korean amyotrophic lateral sclerosis patients with perceptually normal voices. PLoS One 18:e0292460. doi: 10.1371/journal.pone.0292460

Kuo, C., and Berry, J. (2023). The relationship between acoustic and kinematic vowel space areas with and without normalization for speakers with and without dysarthria. Am. J. Speech Lang. Pathol. 32, 1923–1937. doi: 10.1044/2023_AJSLP-22-00158

Lee, S. H., Yu, J. F., Hsieh, Y. H., and Lee, G. S. (2015). Relationships between formant frequencies of sustained vowels and tongue contours measured by ultrasonography. Am. J. Speech Lang. Pathol. 24, 739–749. doi: 10.1044/2015_AJSLP-14-0063

Mefferd, A. S., and Dietrich, M. S. (2020). Tongue-and jaw-specific articulatory changes and their acoustic consequences in talkers with dysarthria due to amyotrophic lateral sclerosis: Effects of loud, clear, and slow speech. J. Speech Lang. Hear. Res. 63, 2625–2636. doi: 10.1044/2020_JSLHR-19-00309

Michaelson, D. M. (2014). APOE ε4: the most prevalent yet understudied risk factor for Alzheimer’s disease. Alzheimers Dement. 10, 861–868. doi: 10.1016/j.jalz.2014.06.015

Mou, Z., Peng, K., Ye, W., Xu, J., Chen, Y., Tong, M., et al. (2025). Acoustic properties of vowel production in Mandarin-speaking patients with Parkinson disease-related hypokinetic dysarthria. J. Craniofac. Surg. 36, e670–e677. doi: 10.1097/SCS.0000000000011233

Neu, S. C., Pa, J., Kukull, W., Beekly, D., Kuzma, A., Gangadharan, P., et al. (2017). Apolipoprotein E genotype and sex risk factors for Alzheimer disease: a meta-analysis. JAMA Neurol. 74, 1178–1189. doi: 10.1001/jamaneurol.2017.2188

Rusz, J., Cmejla, R., Tykalova, T., Ruzickova, H., Klempir, J., Majerova, V., et al. (2013). Imprecise vowel articulation as a potential early marker of Parkinson’s disease: effect of speaking task. J. Acoust. Soc. Am. 134, 2171–2181. doi: 10.1121/1.4816541

Sando, S. B., Melquist, S., Cannon, A., Hutton, M. L., Sletvold, O., Saltvedt, I., et al. (2008). APOE ε4 lowers age at onset and is a high risk factor for Alzheimer’s disease; a case control study from central Norway. BMC Neurol. 8:9. doi: 10.1186/1471-2377-8-9

Sapir, S., Ramig, L. O., Spielman, J. L., and Fox, C. (2010). Formant centralization ratio: a proposal for a new acoustic measure of dysarthric speech. J. Speech Lang. Hear. Res. 53, 114–125. doi: 10.1044/1092-4388(2009/08-0184)

Sapir, S., Ramig, L., Spielman, J., and Fox, C. (2011). “Acoustic metrics of vowel articulation in Parkinson’s disease: vowel space area (VSA) vs. vowel articulation index (VAI),” in Models and Analysis of Vocal Emissions for Biomedical Applications (Firenze: Firenze University Press), 173–175.

Serrano-Pozo, A., Das, S., and Hyman, B. T. (2021). APOE and Alzheimer’s disease: advances in genetics, pathophysiology, and therapeutic approaches. Lancet Neurol. 20, 68–80. doi: 10.1016/S1474-4422(20)30412-9

Scheller, E., Schumacher, L. V., Peter, J., Lahr, J., Mader, I., Kaller, C. P., et al. (2017). APOE moderates compensatory recruitment of neuronal resources during working memory processing in healthy older adults. Neurobiol. Aging 56, 127–137. doi: 10.1016/j.neurobiolaging.2017.04.015

Scheller, E., Peter, J., Schumacher, L. V., Lahr, J., Wehrle, J., Kaller, C. P., et al. (2018). Brain aging and APOE ε4 interact to reveal potential neuronal compensation in healthy older adults. Front. Aging Neurosci. 10:74. doi: 10.3389/fnagi.2018.00074

Shamei, A., Liu, Y., and Gick, B. (2023). Reduction of vowel space in Alzheimer’s disease. JASA Express Lett. 3:035202. doi: 10.1121/10.0017438

Skodda, S., Grönheit, W., and Schlegel, U. (2012). Impairment of vowel articulation as a possible marker of disease progression in Parkinson’s disease. PLoS One 7:e32132. doi: 10.1371/journal.pone.0032132

Skrabal, D., Rusz, J., Novotny, M., Sonka, K., Ruzicka, E., Dusek, P., et al. (2022). Articulatory undershoot of vowels in isolated REM sleep behavior disorder and early Parkinson’s disease. NPJ Parkinsons Dis. 8:137. doi: 10.1038/s41531-022-00407-7

Tavakoli, M., Dadgostar, M., Green, J. R., Salat, D. H., Arnold, S. E., Connaghan, K. P., et al. (2026). Remote identification of APOE-ε4 carrier status in cognitively normal adults via speech acoustics: cross-sectional observational study. JMIR Form. Res. 10:e89830. doi: 10.2196/89830

Teplansky, K. J., Wisler, A., Green, J. R., Heitzman, D., Austin, S., and Wang, J. (2023). Measuring articulatory patterns in amyotrophic lateral sclerosis using a data-driven articulatory consonant distinctiveness space approach. J. Speech Lang. Hear. Res. 66, 3076–3088. doi: 10.1044/2022_JSLHR-22-00320

Themistocleous, C., Kokkinakis, D., Eckerström, M., Fraser, K., and Lundholm Fors, K. (2018a). Effects of Cognitive Impairment on vowel duration. Linguistic Proceedings Series 9(1), 13–18. doi: 10.36505/exling-2018/09/0027/000360

Themistocleous, C., Eckerström, M., and Kokkinakis, D. (2018b). Identification of mild cognitive impairment from speech in Swedish using deep sequential neural networks. Front. Neurol. 9:975. doi: 10.3389/fneur.2018.00975

Vigo, I., Coelho, L., and Reis, S. (2022). Speech-and language-based classification of Alzheimer’s disease: a systematic review. Bioengineering 9:27. doi: 10.3390/bioengineering9010027

Wishart, H. A., Saykin, A. J., Rabin, L. A., Santulli, R. B., Flashman, L. A., Guerin, S. J., et al. (2006). Increased brain activation during working memory in cognitively intact adults with the APOE ε4 allele. Am. J. Psychiatry 163, 1603–1610. doi: 10.1176/ajp.2006.163.9.1603

Yang, L. G., March, Z. M., Stephenson, R. A., and Narayan, P. S. (2023). Apolipoprotein E in lipid metabolism and neurodegenerative disease. Trends Endocrinol. Metab. 34, 430–445. doi: 10.1016/j.tem.2023.05.002

